# Shift in d-slope (reframed V-slope) detects individual changes in exercise tolerance

**DOI:** 10.64898/2026.12.15.26370604

**Authors:** Hirotaka Nishijima, Nanaho Minagawa, Kazuo Kondo, Takeo Ikota

## Abstract

Changes in exercise tolerance (ET) are usually compared between group means. However, ascertaining individual changes in ET is often difficult because of the reproducibility limitations of ET measures, such as peakVO_2_ or anaerobic threshold (AT). We developed a new graphical and mathematical method for detecting individual changes in ET based on a comparison of two d-slopes (reframed V-slopes). The method is based on the observation that the entire V-slope (VCO_2_ vs. VO_2_) during a cardiopulmonary exercise test (CPET) appears to shift rightward with increasing ET. In the d-slope method, VCO_2_ was replaced by a parameter d (VCO_2_ - VO_2_). This transformation, which we previously reported, reframes the V-slope as a simple orthogonal coordinate system in which an index of excess C O_2_: VCO_2_-VO_2_ (y-axis) is plotted against VO_2_ (x-axis). The d transformation of the V-slope (d-slope) resulted in the horizontal progression of an increase in excess VCO_2_ (d) against VO_2_, rather than a diagonal increase in VCO_2_ in the standard V-slope, making changes in VC O_2_ much easier to observe. A rightward shift signifies improvement, whereas a leftward shift signifies worsening.

**Methods:** A CPET database of 118 cardiac patients (mean age 64±9) was analyzed at hospitalization (H) and outpatient (O) stages. CPET was submaximal, with tests terminated after the detection of AT. To statistically compare data points on two d-slopes, a computer program was developed to find the closest H/O pairs of d; the VO_2_ values at similar d levels were then compared by paired t-test. A significantly greater VO2 value (p < 0.05) indicated improvement. The mean difference in VO_2_ at similar d levels was termed the VO_2_ shift (mL/min V O_2_).

**Results:** A significant mean positive V O_2_ shift (mL/min) was observed in 63 cases (196 ± 148), a negative shift in 36 cases (-128 ± 86), and unchanged in 11 cases (-0.7 ± 9.8), whereas the mean overall difference in d (mL/min) was 0.057 ± 0.50 (p=0.231). The mean VAT (mL/min) for the entire group (n=119) improved from 567±166 to 624±199 (p<0.001). The correlation coefficient (r) was 0.768 (p<0.001) for VO2 shift vs. VAT change. In the d-slope improvement, unchanged, and worsening groups, the mean VAT changes (mL VO_2_) were 126 ± 107 (p<0.001), 43 ± 56 (p=0.030), and -79 ± 108 (p<0.001), respectively.

**Conclusion:** Individual changes in exercise tolerance were detected based on the sequential shift of the d-slope, a reframed V-slope.

## Introduction

To measure changes in aerobic exercise capacity is critical during cardiac rehabilitation **(1**,**2)**. This is usually done by measuring peak oxygen uptake (peakVO_2_) or anaerobic threshold (AT). Both measures are usually analyzed using group means. However, attempting to compare changes in an individual presents a problem. Both measures have significant reliability limitations **(3-9)**. PeakVO_2_ is dependent on the patient’s effort. AT is independent of the patient’s effort; however, it depends on the observer assessing AT.

One of the most fundamental physiological relationships during cardiopulmonary exercise testing (CPET) is the V-slope: VCO_2_ vs VO_2_, popularized by Wasserman **(10)**. The underlying basis of the V-slope suggests that improved aerobic capacity should be associated with less C O_2_ production relative to VO_2_ uptake (shift to the right) and decreased one with more VCO_2_ production against VO_2_ (shift to the left). This shift in the VCO_2_ vs VO_2_ relationship after an intervention should be graphically apparent when two V-slopes (pre- and post-intervention) are plotted on the same graph. Unfortunately, in the standard V-slope graph, changes proceed diagonally, and the separation between two curves may be difficult to discern clearly. We previously demonstrated **(11)** that, by plotting a parameter, d (VCO_2_ – VO_2_), against VO_2_, changes in VCO_2_ (d) proceed horizontally against time, work rate, or VO_2_, much as blood lactate is plotted (lactate curve). By comparing the whole curves before and after an intervention, rather than at single-point measures such as AT or peakVO_2_, we may be more confident in identifying individual changes in exercise tolerance. AT and peakVO_2_ are single points on the whole V-slope curve.

The purpose of this study was to develop a method to quantify the sequential shift in the VO_2_ vs VCO_2_ relationship using the d-transformation and compare the results with those obtained from single-point measures of exercise tolerance, such as AT or peak VO_2_.

## Materials and methods

This study was a substudy of the main study, in which the reliability of AT determination during a single cardiac rehabilitation session was assessed **(12)**. Approval was obtained from the institutional review board of Caress-Sapporo Hokko Memorial Hospital. The original database consisted of 130 patients who underwent CPET twice, during the hospitalization (H) stage of cardiac rehabilitation and during the outpatient stage (O). From this database, 15 cases were excluded because the exercise protocol differed between tests and/or the exercise stage did not progress beyond the warm-up phase, leaving 115 cases for analysis (115 pairs of data including hospital (H) and outpatient (O) stages). Written informed consent was obtained before the exercise tests. The tests were mostly submaximal, and exercise was stopped when AT was confirmed on the respiratory measurement monitor. AT was detected using the modified V-slope method of Sue **(13)**. Other reasons for the termination of exercise were elevation of systolic blood pressure up to 200mmHg and the occurrence of ventricular arrhythmias. CETP was performed using a stationary bike and a breath-by-breath analyzer (AE300S, Minato Ikagaku, Tokyo, Japan). The breath-by-breath data were downloaded from the system into an Excel spreadsheet and transformed into an 8-breath moving average. ECG was monitored, and blood pressure was measured every minute. The demographic and clinical data are summarized in Table 1.

**Table 1.** Characteristics of the study population and final cardiopulmonary exercise test values.

| Characteristics of the study population |  |  |
|---|---|---|
| Age (years) | 64.6±11.0 |  |
| Sex (male/female) | 96/16 |  |
| Body height (cm) | 165.9±11.6 |  |
| Body weight (kg) | 66.1±10.8 |  |
| Days between inpatient and maintenance outpatient phase (days) | 126.7±25.3 |  |
| Underlying condition (%) |  |  |
| Post-open-heart surgery | 30 |  |
| Coronary artery disease | 43 |  |
| Heart failure | 24 |  |
| Others | 1 |  |
| Medications (%) |  |  |
| β-blockers | 51 |  |
| ACE-inhibitors | 23 |  |
| ARB | 31 |  |
| Ca-antagonists | 33 |  |
| Diuretics | 49 |  |
| Inotropics | 8 |  |
| Antidiabetic drugs | 31 |  |
| Lipid-lowering drugs | 57 |  |
| End-exercise values of cardiopulmonary exercise test | Inpatient | outpatient |
| Work rate (watt) | 67.8±19.9 | 83.0±25.8 |
| Borg RPE Scale: shortness of breath | 13.±1.9 | 13.3±1.9 |
| Borg RPE Scale: leg fatigue | 13.9±2.1 | 14.8±1.9 |
| Heart rate (bpm) | 113.1±22.2 | 118±20 |
| Oxygen uptake (mL/min) | 872±263 | 1058±363 |
| Oxygen uptake per weight (mL/min/kg | 12.9±3.1 | 15.6±3.9 |
| Respiratory exchange rate | 1.15±0.10 | 1.19±0.12 |

Note: Data are presented as mean ± SD or number of patients (percent of patients)
ACE, angiotensin-converting enzyme; ARB, angiotensin receptor blocker; Ca, calcium; BMI, body mass index; RPE, rating of perceived exertion (Borg RPE scale /20)

## Methods

### The parameter d was calculated as VCO_2_ – VO_2_, as reported previously (11)

Figure 1 illustrates the principle of the d-transformation. Fig 1A shows the original V-slope (VCO_2_ vs VO_2_). Figure 1B shows the d-slope, with VO_2_ on the x-axis. This graph aligns with the original V-slope. Figure 1C shows the d-slope, with time on the x-axis. This graph aligns with the ventilatory equivalent and end-tidal plots. Figure 2 illustrates the contrast between the V-slope and d-slope in detecting a shift between two slopes (H/O). Fig 2A illustrates a rightward shift (improvement), Fig 2B shows no shift (unchanged), and Fig 2C illustrates a leftward shift (worsening). Because of its oblique or diagonal progression and large triangular bas here VO_2_ and VCO_2_ increase in a 1:1 ratio without contributing to detecting VCO_2_ changes, the conventional V-slope does not separate two curves as clearly as with the d slope. The d-transformation reframes the V-slope as a simple orthogonal coordinate system in which an index of excess CO_2_, d: VCO_2_-VO_2_ (y-axis), is plotted against VO_2_ (x-axis). This allows changes to proceed horizontally, as expected for changes in the y-axis variable.

**Figure 1.**
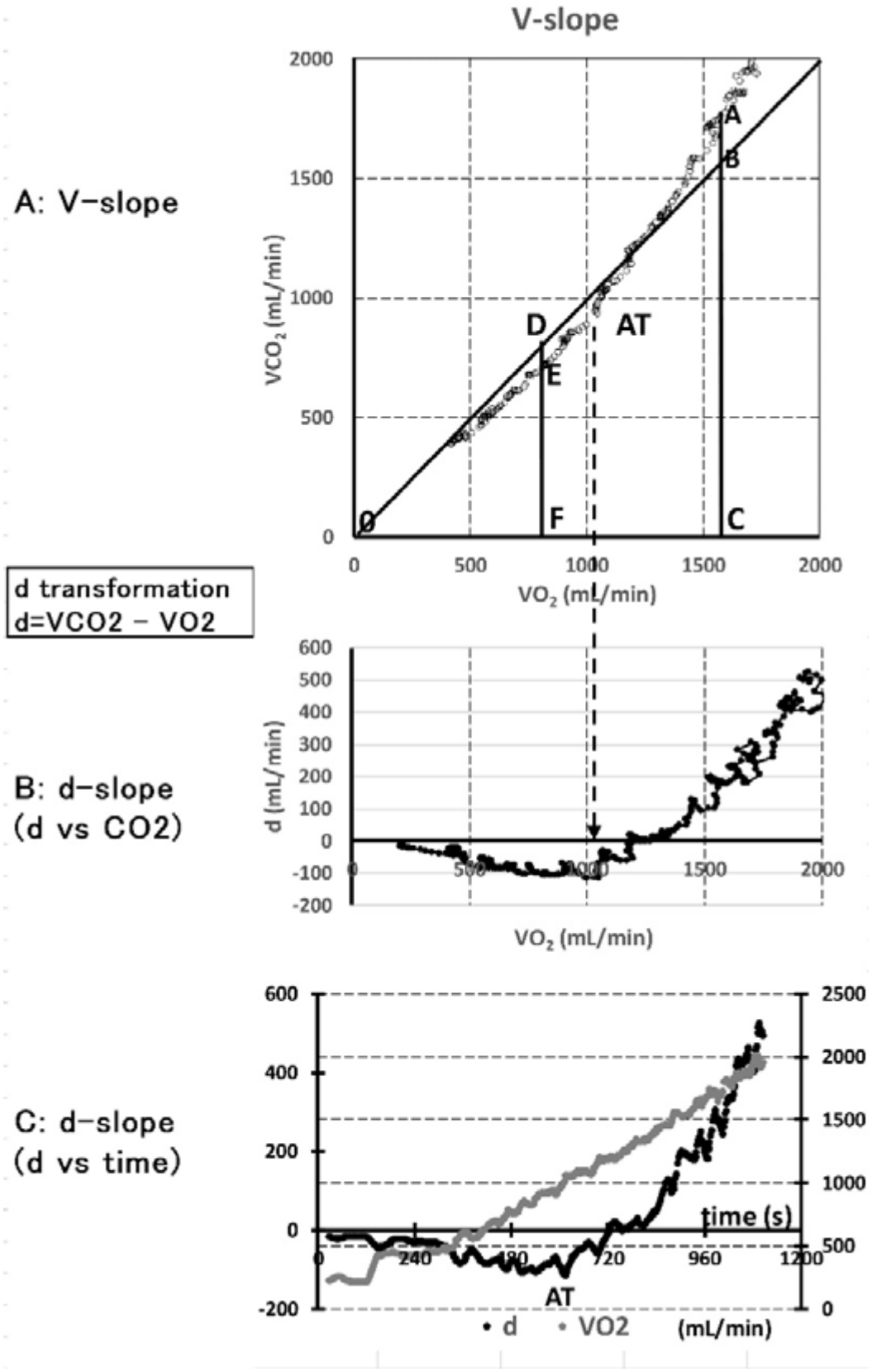
Figure 1A demonstrates how d: VCO_2_ – VO_2_ is calculated. The value AB (d) = AC – BC. As B is on the R=1 diagonal line, BC = OC. Therefore, AB (d) = VCO_2_ -VO_2_. DE is calculated in the same way, with the d being negative. Figure 1B shows the d-slope, with d on the y-axis and VO_2_ on the x-axis. This graph is aligned with the V-slope. Figure 1C shows the d-slope, with d on the y-axis and time on the x-axis. This graph aligns with the ventilatory equivalent and end-tidal graphs. The gray plot, VO_2_ is shown only for reference only. The graph was adapted from reference 11, with modifications.

**Figure 2.**
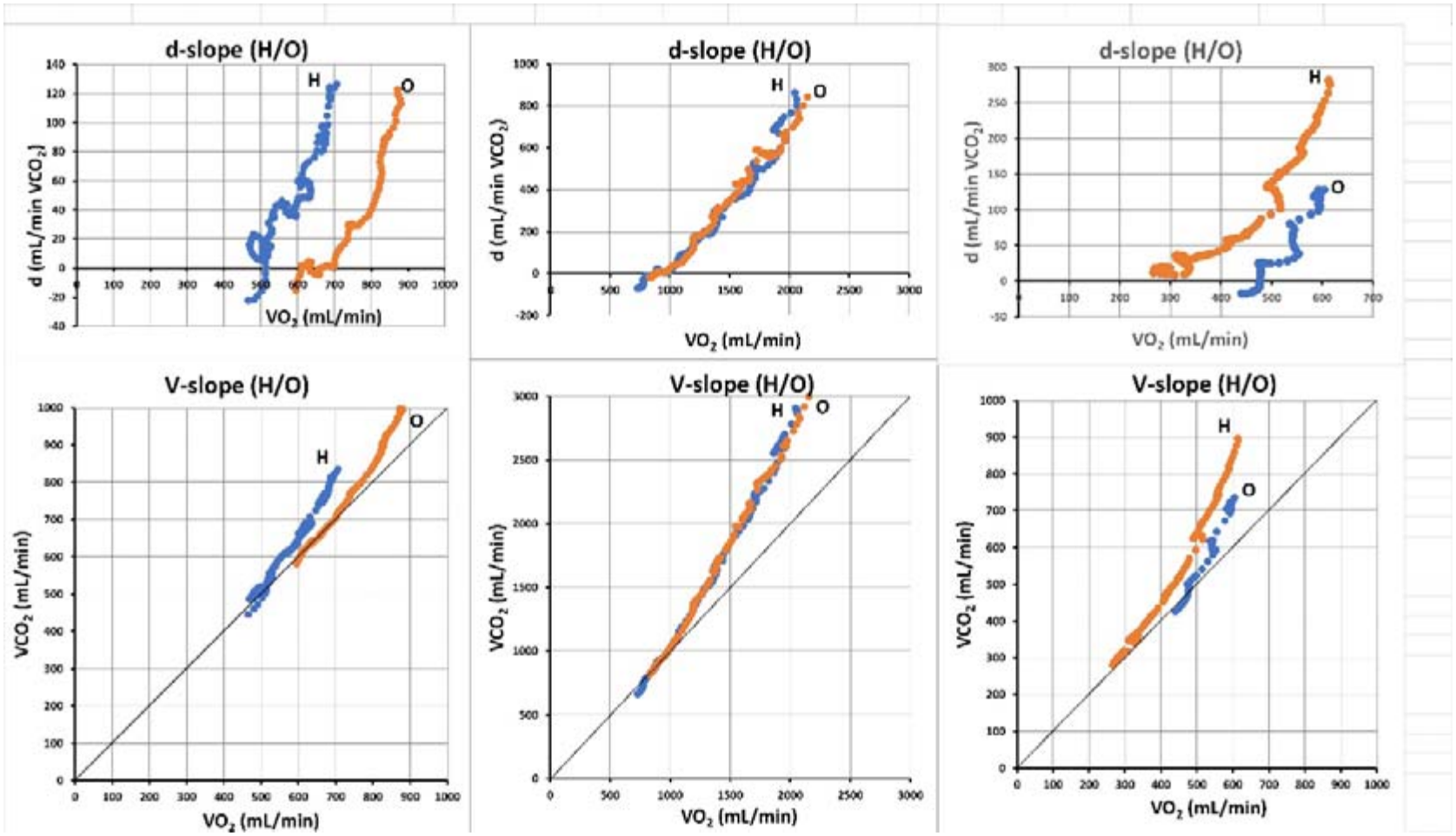
Figure 2A shows the rightward shift (improvement) of the d-slope (top) and V-slope (bottom). The blue slope denotes the initial H stage, and the yellow slope denotes the subsequent O stage. Figure 2B shows no shift. Figure 2C shows a leftward shift (worsening). Data points below AT were not used because the data points in this region generally overlapped.

### Comparison of VO_2_ at similar d levels

The statistical comparison of the two d-slopes was performed by comparing VO_2_ values at similar d values. If the VO_2_ value at one stage (H) was higher than that at the other stage (O) under similar d values, this indicated an improvement; conversely, a lower VO_2_ value indicated a worsening. Similar d values from the two stages were obtained by a computer program, as follows (Fig. 3). The d-VO_2_ data pairs from the two stages (H-stage data coded as seq#1, and O-stage data coded as seq#2 and shaded in yellow) were mixed and sorted in descending order. Immediately adjacent H/O or O/H pairs were selected, whereas intervening O-only or H0only data points were ignored. This process yielded pairs of similar d values, for which the corresponding VO_2_ values were statistically compared using a paired t-test. The average H/O difference in paired d values was only 0.057 ± 1.50 (mL/min VO_2_, p=0.231). The difference in VO_2_ between the H and O was termed the VO_2_ shift, with a positive value indicating improvement and a negative value indicating worsening of aerobic capacity.

**Figure 3:**
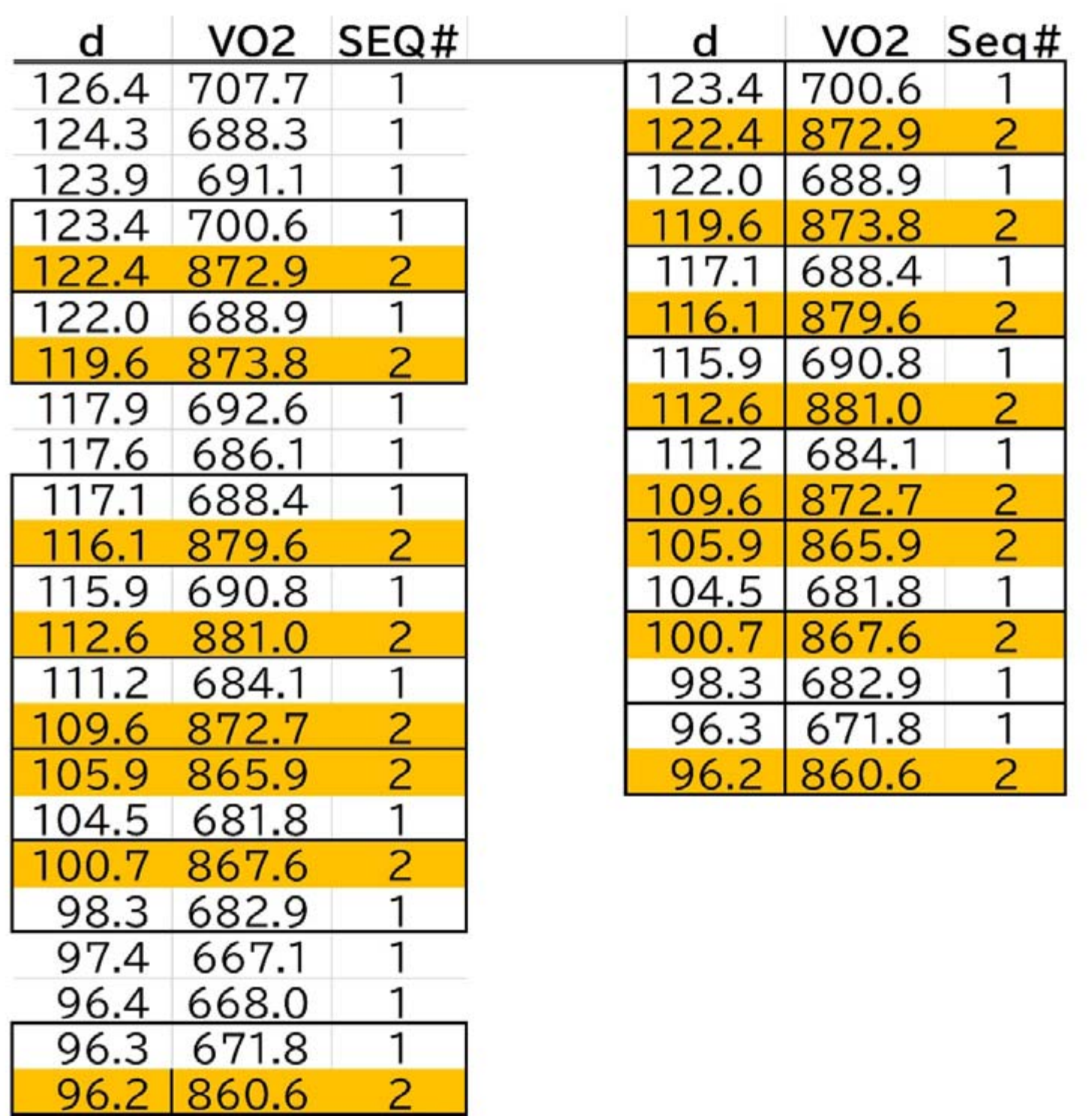
Left column: Excel combines the data set from the H and O stages (coded as SEQ#1 and 2) and arranges them in descending order of d. The O stage data are shaded in yellow. Right column: A computer program identifies the immediately adjacent H/O pairs (SEQ 1/2 pairs). Data without corresponding pairs are deleted.

Comparison between two independent groups was performed using Student’s t-test, and paired data were analyzed by paired t-test. A p-value of <0.05 was deemed significant. Correlation between two variables was performed using Pearson’s correlation.

## Results

The clinical characteristics and CPET results are shown in Table 1. Inspection of the two d slopes revealed that about 80 % of the H/O d plots were either clearly separated or touched only over a short segment, whereas in 20% of cases the two curves overlapped along their entire length. Therefore, in most cases, a t-test was not necessary to identify a difference. A significant mean positive VO_2_ shift (improvement) was observed in 63 cases (196 ± 148), a negative shift in 36 cases (-128 ± 86), and unchanged in 11 cases (-0.7 ± 9.8) (Table 2), whereas the mean difference in d values (mL/min) was 0.057 ± 0.50 (p=0.231). <u>In</u> the entire group (n=119), the mean VAT (mL/min) improved from 567±166 to 624±199 (p<0.001). The correlation coefficient (r) was 0.768 (p<0.001) for VO_2_ shift vs. VAT change (Fig 4). In the groups with improved, unchanged, and worsened d-slopes, the mean VAT changes (mL VO_2_) were 126 ± 107 (p<0.001), 43 ± 56 (p=0.030), and -79 ± 108 (p<0.001), respectively.

**Table 2.** Comparison of those who improved (right shift), remained unchanged (no shift), or worsened (left shift), judged by the d-slope shift.

| d-slope shift | Improved | Unchanged | Worsened | p |
|---|---|---|---|---|
| n | 65 | 11 | 36 |  |
| AT (mL/min) | 548±163 | 568±175 | 613±170 | 0.183 |
| Change in AT (mL/min VO2) | 126 ±107 | 43 ±56 | -79±108 | <0.001 |
| Change in d slope (mL/min VO2) | 196±148 | -0.7±9.8 | -128±86 |  |

**Figure 4:**
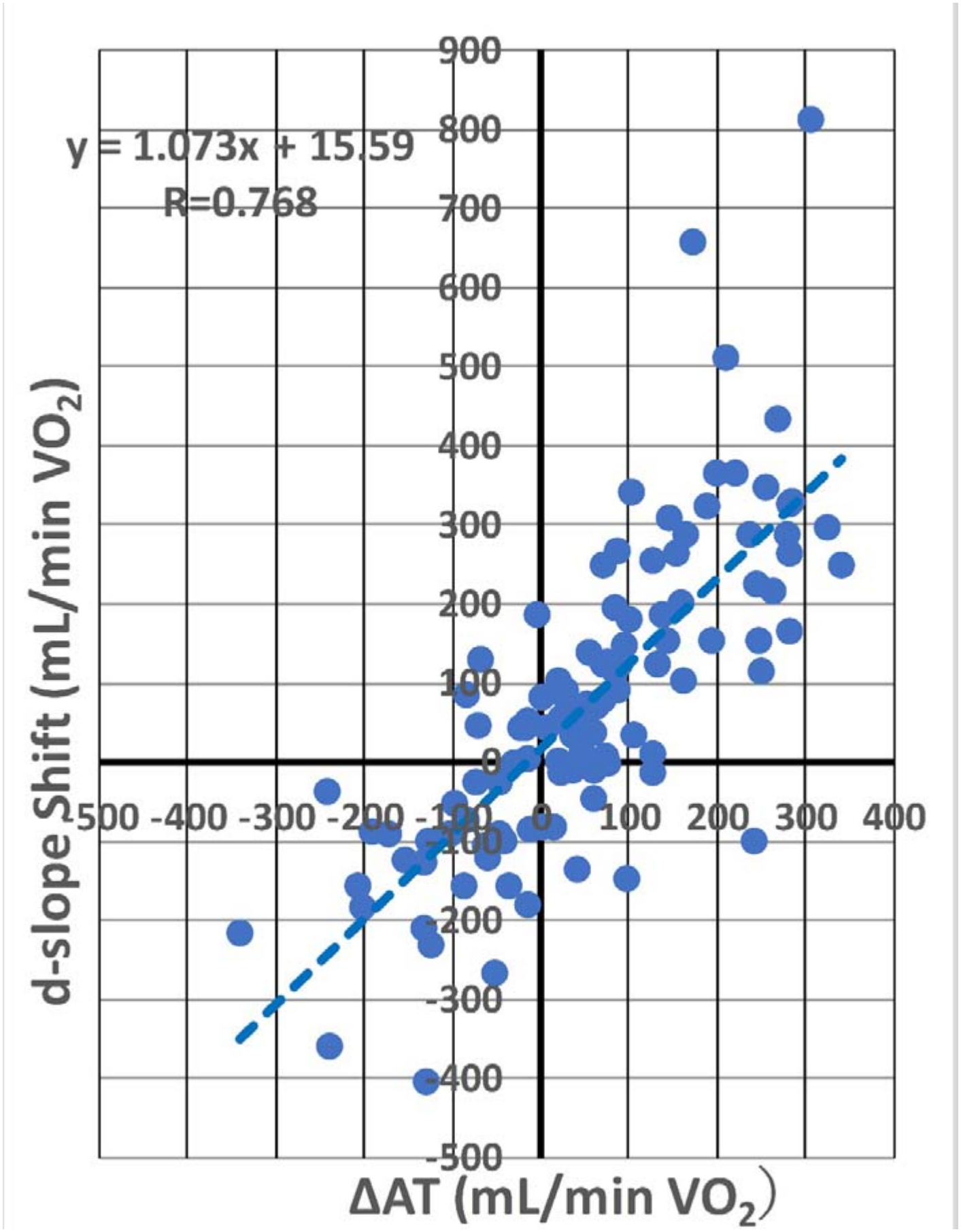
Correlation between the d-slope change and AT change. Note that the regression coefficient is almost one (1.07), suggesting that the difference between the two d-slopes (H/O) is equal to the difference in AT between the H and O stages.

## Discussion

We developed a new means of visualizing and quantifying individual change in exercise tolerance by utilizing a shift in the V-slope. The standard V-slope is a physiological way to express an individual’s aerobic exercise capacity; however, it is not an optimal way to visualize individual changes. First, changes occur along the diagonal axis of the graph, although the V-slope itself is drawn orthogonally. This is not natural for the viewer, who normally looks at the graph horizontally. Second, changes are somewhat underrepresented, because the dominant portion of the graph is occupied by the baseline portion, with a constant ratio of VCO_2_ to VO_2_ (1:1), which does not contribute to detecting a change. This decreases the gain of the change. We developed a new way to reframe the V-slope so that, in the new coordinate system, the y-axis value is d: VCO_2_ – VO_2_ and the x-axis value is VO_2_ (unchanged), where a change in VCO_2_ (d) proceeds horizontally along the x-axis. This is similar to how blood lactate is plotted against time, work rate, or VO_2_. The d-slope may be viewed in the same way as the lactate curve. We also devised a way to use a statistical test to compare two slopes/curves by comparing the achieved VO_2_ value at similar levels of d (excess VCO_2_).

When assessing the overall effectiveness of a training program in a group of people, we can easily perform a statistical test to determine whether the mean change is significant. However, when focusing on a single individual in the group, we are less certain about the change, because peak VO_2_ and AT have substantial reproducibility problems. When we use a commonly used index of reproducibility, for example, Bland-Altman’s limits of agreement (LOA), the two standard deviations of the differences between the two measurements of AT or peakVO_2_ (±300 ml/min) (3-9,12), individual changes in peakVO_2_ or AT are often within these variations.

We wondered whether the changes in the V-slope itself could be used to better detect changes in exercise tolerance. As both peak VO_2_ and AT are on the V-slope, a change/shift in the whole V-slope may be a better measure for assessment. As we pointed out, the d-slope is better suited than the original V-slope for viewing changes. The d-slope may be viewed in the same way as the lactate curve. As far as we could determine from our search, most studies have been conducted in normal men or athletes on the changes in the lactate curve before and after interventions **(14-16)**. Exercise training has been shown to shift the curve to the right. Most discussions and illustrations of the use of the lactate curve to gauge training come from sports training websites **(17-18)**. Clinical reports are limited. In patients with heart failure, Sullivan compared lactate curves before and after exercise training **(19)**. Valborgland **(20)** compared the area under the lactate curve (AUC). The limited use of the lactate curve in clinical studies is probably due to the need for multiple blood samplings.

We could not find any reports on the changes in the V-slope before and after an intervention, except for one, our own study **(21)**. Part of the reason for this may be that the V-slope is not particularly suited for comparing one curve with another because of its visual presentation characteristics, as discussed earlier.

### Limitations of the study

First, the relation between changes in peak VO_2_, the gold standard of aerobic exercise capacity, and changes in the d-slope could not be obtained, because the exercise tests were not performed to the symptom-limited maximum. However, changes in AT were significantly related to changes in the d-slope. Second, the relationship between symptoms and changes in the d-slope was not obtained. Third, changes in the d-slope only measure a change; a baseline value of exercise tolerance is also required, although peak VO_2_ or AT may serve as such a value. Fourth, the reproducibility of the d-slope was not assessed.

In conclusion, a graphical and statistical method was developed to compare sequential changes in the V-slope. To better visualize changes, a parameter, d; VCO_2_-VO_2_, which we had used previously, was introduced and plotted against VO_2_, creating a reframed V-slope curve, the d-slope. This simple graphical presentation made the shift more readily observable. Changes in the d-slope from the hospitalization to the outpatient stage correlated significantly with changes in AT.

## Data Availability

All data produced in the present study are available upon reasonable request to the authors

## Ethics statement

The study was approved by the Hokko Memorial Hospital Ethics Committee. The study was conducted in accordance with local legislation and institutional requirements. Written informed consent for participation was not required from the participants because this study was a retrospective observational study based solely on historical medical records, and the personal information of the study participants was completely anonymized for the analysis. Therefore, individual written informed consent was waived with the approval of the Ethics Committee. Instead, an opt-out procedure was implemented, in which information about the study was posted within the hospital to ensure participants were informed and had the opportunity to opt out.

## Author contributions

HN: Conceptualization, Formal analysis, Investigation, Methodology, Project administration, Validation, Writing – original draft, Writing – review & editing. NM: Conceptualization, Investigation, Methodology, Writing – review & editing. KK: Conceptualization, Investigation, Methodology, Writing – review & editing. TI: Methodology, Writing – review & editing.

## Author Approval

All authors have seen and approved the manuscript.

## Acknowledgments

We thank all members of the cardiac rehabilitation team at the hospital who supervised cardiopulmonary exercise tests during the study period. We thank the Sapporo University Scholarly Communication Center Library, Sapporo, Japan, for assistance with the literature collection.

## REFERENCES

1. Valkeinen, H., Aaltonen, S., Kujala, U.M. (2010). Effects of exercise training on oxygen uptake in coronary heart disease: a systematic review and meta-analysis. Scand J Med Sci Sports. 20(4):545–555. doi: 10.1111/j.1600-0838.2010.01133

2. Crisci, G., De Luca, M., D’Assante, R., Ranieri, B., D’Agostino, A., Valente, V., et.al. (2022). Effects of Exercise on Heart Failure with Preserved Ejection Fraction: An Updated Review of Literature. J Cardiovasc Dev Dis. 9(8):241. doi: 10.3390/jcdd9080241.

3. Bensimhon, D. R., Leifer, E. S., Ellis, S. J., Fleg, J. L., Keteyian, S. J., Piña I., et al.; HF-ACTION Trial Investigators. (2008). Reproducibility of peak oxygen uptake and other cardiopulmonary exercise testing parameters in patients with heart failure (from the Heart Failure and A Controlled Trial Investigating Outcomes of exercise traiNing). Am J Cardiol. 102(6):712–717. doi: 10.1016/j.amjcard.2008.04.047.

4. Keteyian, S. J, Brawner, C. A., Ehrman, J. K., Ivanhoe, R., Boehmer, J. P., and Abraham, W. T.; PEERLESS-HF Trial Investigators. (2010). Reproducibility of peak oxygen uptake and other cardiopulmonary exercise parameters: implications for clinical trials and clinical practice. Chest. 138(4):950–955. doi: 10.1378/chest.09-2624.

5. Decato, T. W., Bradley, S. M., Wilson, E. L, and Hegewald, M. J. (2018). Repeatability and Meaningful Change of CPET Parameters in Healthy Subjects. Med. Sci. Sports Exerc. 50(3):589–595. doi: 10.1249/MSS.0000000000001474

6. Myers, J., Goldsmith, R. L., Keteyian, S. J., Brawner, C. A., Brazil, D. A., and Aldred, H. (2010). The ventilatory anaerobic threshold in heart failure: a multicenter evaluation of reliability. J Card Fail. 216(1):76–83. doi: 10.1016/j.cardfail.2009.08.009.

7. Dolezal, B. A., Storer, T. W., Neufeld, E. V., Smooke, S., Tseng, C. H., and Cooper, C. B. (2017). A Systematic Method to Detect the Metabolic Threshold from Gas Exchange during Incremental Exercise. J. Sports Sci Med. 8;16(3):396–406. eCollection.

8. Scott, J. M., Haykowsky, M. J., Eggebeen, J., Morgan, T. M., Brubaker, P. H. and Kitzman, D. W. (2012). Reliability of peak exercise testing in patients with heart failure with preserved ejection fraction. Am J Cardiol 110(12):1809–1813. doi: 10.1016/j.amjcard.2012.08.015.

9. Barron, A., Dhutia, N., Mayet, J., Hughes, A.D., Francis, D.P., Wensel, R. (2014). Test-retest repeatability of cardiopulmonary exercise test variables in patients with cardiac or respiratory disease. Eur J Prev Cardiol. 21(4):445–453. doi: 10.1177/2047487313518474.

10. Wasserman K, Hansen JE, Sue DY, Stringer WW, Sietsema KE, Sun X-G, Whipp BJ. Principles of Exercise Testing and Interpretation: Including Pathophysiology and Clinical Applications. 5th ed. Philadelphia: Lippincott Williams & Wilkins; 2012. p. 84–6.

11. Hirotaka Nishijima, Kazuyuki Kominami, Toko Katsuragawa, Masatoshi Akino. Time-based V-slope for determination of anaerobic threshold. PeerJ 2026 Jun 9:14:e20847.doi: 10.7717/peerj.20847. eCollection 2026.

12. Minagawa N, Kondo K, Nishijima H, Mori Y, Ikota T. How consistent is the determination of the anaerobic threshold among members of the same cardiac rehabilitation team? Front Physiol. 2026 Sep 30;17:1914264. doi: 10.3389/fphys.2026.1914264. eCollection 2026.

13. Sue DY, Wasserman K, Moricca RB, Casaburi R. Metabolic acidosis during exercise in patients with chronic obstructive pulmonary disease. Use of the V-slope method for anaerobic threshold determination. Chest. 1988;94(5):931–8. doi:10.1378/chest.94.5.931.

14. Arcoverde-Mello, AP, Andrade-Souza, VA, Learsi, SK, Tomazini, F, Ataide-Silva, T, J Kuang, Bertuzzi, R, Leandro, CGL, D J Bishop, DJ, Lima-Silva Ghiarone, T, Silva, KAS. (2025). Twice-a-day exercise increases acute MCT1 gene expression in skeletal muscle but does not change the lactate curve after 3 weeks of training in adult men. Braz J Med Biol Res 2025 Oct 17:58:e14500. doi: 10.1590/1414-431X2025e14500. eCollection 2025.

15. Hurley BF, Hagberg J M, Allen W K, Seals DR, Young JC, Cuddihee R W,, Holloszy J O. Effect of training on blood lactate levels during submaximal exercise. J Appl Physiol Respir Environ Exerc Physiol.1984 May;56(5):1260–4. doi: 10.1152/jappl.1984.56.5.1260.

16. MacRae HS, Dennis SC, Bosch AN, Noakes TD. Effects of training on lactate production and removal during progressive exercise in humans. J Appl Physiol (1985). 1992 May;72(5):1649–56. doi: 10.1152/jappl.1992.72.5.1649.

17. Trainingpeaks. A Coach’s Guide to Lactate Testing. (2026). https://www.trainingpeaks.com/coach-blog/lactate-threshold-testing-better-performance/ [Accessed July 16, 2026]

18. INSCYD. How To Interpret a Shift in Lactate Curves – The Right Way. (2026) https://inscyd.com/article/how-to-interpret-a-shift-in-lactate-curves-the-right-way/ [Accessed July 16, 2026]

19. Sullivan, M. J., and Cobb, F. R. (1990). The anaerobic threshold in chronic heart failure. Relation to blood lactate, ventilatory basis, reproducibility, and response to exercise training. Circulation. 81(1 Suppl):II47–58.

20. Valborgland, T., Isaksen, K., Munk, P. S., and Larsen, A. I. (2021). Blood Lactate AUC Is a Sensitive Test for Evaluating the Effect of Exercise Training on Functional Work Capacity in Patients with Chronic Heart Failure. Rehabil Res Pract. 2021:6619747. doi: 10.1155/2021/6619747. eCollection 2021.

21. Nishijima, H., Kondo, K., and Sakurai, S. (2019). A Method to Detect Individual Changes in Exercise Tolerance (Abstract 9579). Circulation Volume 140, Number Suppl_1.

